# Who chooses the hormonal IUD? Cross-sectional survey findings from 80 public-sector facilities in Kenya, Malawi and Nigeria

**DOI:** 10.64898/2026.12.21.26371153

**Authors:** Holly M. Burke, Jessica Mackness, Ekerette Emmanuel Udoh, Winnie Amollo, Emmanuel Chimwezi, Alice Olawo, Helen Anyasi, Elena Lebetkin, Andrée Sosler, Fannie Kachale, Ezechukwu Nwokoma, Albert Ndwiga, Mary Mulombe-Phiri

## Abstract

**Objective:** To document the characteristics and motivations of users of the hormonal intrauterine device (HIUD) receiving the method through routine public-sector service delivery and generate real-world evidence to inform global introduction and scale-up strategies.

**Methods:** From March 2024 to February 2025, exit surveys were conducted with HIUD adopters aged 15-49 at 80 public facilities across Nigeria, Kenya, and Malawi. Facilities were purposefully selected by Ministries of Health to reflect national introduction strategies. Surveys captured demographic characteristics, family planning history, sources of HIUD information, and reasons for method adoption. Data were analyzed descriptively.

**Findings:** A total of 2,725 women were surveyed, including 1,221 in Nigeria, 798 in Kenya, and 706 in Malawi. Across countries, adopters were predominantly parous women around 30 years of age and 84%-93% had previously used modern contraception. However, 46%-57% had never used a long-acting reversible contraceptive (LARC) method. Nearly all (over 90%) heard about the HIUD from a provider, around half (45%-55%) making the decision to use the HIUD on the day of insertion. The most cited reasons for choosing the HIUD were its effectiveness and long duration of use, while anticipated menstrual bleeding changes were also frequently reported.

**Conclusion:** HIUD adopters demonstrated similar demographic and contraceptive profiles across three national introduction programs and most heard about the method from providers, highlighting the importance of counseling. The substantial proportion of adopters without prior LARC experience suggests that the HIUD may broaden contraceptive choice by appealing to women who might not otherwise select a LARC. Strengthening provider counseling and ensuring accurate communication about HIUD effectiveness, duration, and expected menstrual bleeding profile may support informed choice and facilitate successful public-sector integration.

## INTRODUCTION

The levonorgestrel-releasing intrauterine device, commonly referred to as the hormonal IUD (HIUD), is a highly effective long-acting reversible contraceptive (LARC) that provides additional non-contraceptive benefits, including reduced menstrual bleeding and pain and potential alleviation of anemia for some users (1, 2). These attributes may make the HIUD attractive to women seeking both pregnancy prevention and desired menstrual changes.

Despite these advantages, access to the HIUD in low- and middle-income countries (LMICs) has historically been limited because of high commodity costs and constrained product availability. In 2021, quality-assured hormonal IUD products were added to the procurement catalogs of the United Nations Population Fund (UNFPA) and the United States Agency for International Development (USAID) for the first time. This milestone increased the availability of affordable products for public-sector procurement and facilitated broader introduction of the method in LMICs (1, 3). Today, nearly 50 LMICs are in active introduction or are preparing to introduce the HIUD (4). This includes Nigeria which initiated public-sector introduction in 2021, followed by Kenya in 2022 and Malawi in 2023.

Nigeria, Kenya, and Malawi represent diverse family planning contexts in sub-Saharan Africa. Modern contraceptive prevalence among married women is substantially lower in Nigeria (15%) than in Kenya (56%) and Malawi (66%) (5-7). Levels of unmet need for family planning vary across the study settings, ranging from approximately 15% among married women in Kenya to around 21% among married women in Nigeria, while Malawi continues to have comparatively high contraceptive use and lower unmet need (13%) than many countries in the region. Despite these differences, use of intrauterine contraception has remained low across all three countries, even with the longstanding availability of the copper IUD, as reflected in reported IUD prevalence ranging from less than 1% in Nigeria and approximately 1% in Malawi to 4% in Kenya. This low uptake suggests a potential opportunity for the HIUD, with its unique characteristics and non-contraceptive benefits, to make intrauterine contraception more appealing to women in the region.

Evidence from pilot introduction programs suggests that the HIUD is highly acceptable to both clients and providers and may expand contraceptive choice by attracting women who would not otherwise select a long-acting method. Studies conducted through the Learning about Expanded Access and Potential of the LNG-IUS (LEAP) initiative and other pilot introduction programs generated evidence on client and provider experiences with the method, developed preliminary adopter profiles, and documented high levels of user satisfaction in pilot settings (8-12). Research from Nigeria found that between one-quarter and one-third of HIUD adopters reported they would have chosen no contraceptive method had the HIUD not been available, while studies in Kenya and Zambia found that approximately 30% would have selected a short-acting method instead (9, 13). Collectively, these findings suggest that the HIUD may fill an important gap in the contraceptive method mix and reach women whose needs are not met by existing options.

However, most evidence on HIUD adoption in LMICs comes from pilot programs, demonstration projects, social franchise networks, or limited geographic areas (8-11, 13). As countries move from pilot introduction to public-sector provision at scale, little is known about who adopts the HIUD under routine service delivery conditions, how women learn about the method, and the factors influencing method choice. Understanding who is adopting the HIUD and why can inform demand-generation strategies and help determine the method’s potential to fill gaps in the contraceptive method mix, including among women whose needs may not be met by existing methods. To our knowledge, no previous study has examined the characteristics, information sources, and motivations of HIUD adopters across multiple countries during routine public-sector service delivery.

To address this evidence gap, we conducted a multi-country study of HIUD adopters receiving the method through routine public-sector service delivery in Nigeria, Kenya, and Malawi during the early phases of national scale-up. This study was conducted under Research on the Scale-up of the Hormonal IUD in New and Emerging Markets (SHINE), a four-year project (2022-2026) implemented by FHI 360 and local partners in collaboration with the Ministries of Health in Kenya, Malawi and Nigeria. SHINE aimed to generate evidence to inform the introduction and scale-up of the HIUD and guide future introduction of similar family planning methods.

## METHODS

### Study Design and Setting

We conducted a cross-sectional exit survey of HIUD adopters receiving the method through routine public-sector family planning services in Nigeria, Kenya, and Malawi. Data were collected between March 2024 and February 2025 at 80 public-sector facilities participating in national HIUD introduction and scale-up efforts.

Facilities were purposively selected by Ministries of Health and implementing partners to reflect national introduction strategies and diverse geographic settings. In Kenya, 32 facilities were selected across four counties (Homa Bay, Kisumu, Kakamega, and Nakuru) identified for early implementation in the Kenya Hormonal Intra-Uterine Device Roll-Out and Scale-Up Plan. In Nigeria, 32 facilities were selected across four states (Bauchi, Nasarawa, Oyo, and Ebonyi) identified for implementation of the National Hormonal Intrauterine Device Introduction and Scale-up Plan and representing four of the country’s six geopolitical zones. In Malawi, 16 facilities were selected across 12 districts (Blantyre, Chikwawa, Dowa, Karonga, Lilongwe, Machinga, Mangochi, Mulanje, Mzimba North, Mzimba South, Salima, and Zomba) spanning the Northern, Central, and Southern regions and identified for early HIUD introduction. In collaboration with national and subnational reproductive health stakeholders, facilities were selected because they were among the first public-sector facilities participating in HIUD introduction efforts and were scheduled to receive provider training and commodity supplies during the study period.

### Participant Recruitment and Eligibility

Women were eligible to participate if they had received an HIUD on the day of recruitment at a study facility, were aged 15-49 years, and provided informed consent. One trained female research assistant was stationed at each participating public-sector facility for a six-month period. After HIUD insertion, family planning providers used a recruitment script approved by the ethics committees to introduce the study to clients and referred interested clients to the research assistant. Research assistants then obtained informed consent from interested clients, assessed their eligibility, and enrolled those who met the study criteria. All recruitment and enrollment procedures occurred after clients had completed their family planning visits and received the HIUD, ensuring that study participation did not influence contraceptive method selection. Participation was voluntary and did not affect receipt of health services.

No formal sample size calculation was performed; instead, we used a census approach and attempted to enroll all eligible HIUD adopters presenting at participating facilities during the study period.

### Data Collection

Following enrollment, participants completed an interviewer-administered exit survey in a private location within or near the facility. Surveys were administered by the research assistants using KoboToolbox, an electronic data collection platform, on tablets. A standardized questionnaire was developed for use across all three countries and adapted for local languages and terminology. Survey instruments were translated into local languages and pretested prior to data collection. Surveys were conducted in participants’ preferred language, including English, Kiswahili, or Dholuo in Kenya; English, Hausa, Igbo, or Yoruba in Nigeria; and English, Chichewa, Yao, or Tumbuka in Malawi.

The survey collected information on sociodemographic characteristics, reproductive history, prior contraceptive use, sources of information about the HIUD, reasons for choosing the method, and experiences with family planning counseling and HIUD insertion.

### Data Analysis

Survey data were analyzed using StataNow version 19.5 (14). Descriptive analyses were stratified by country to characterize HIUD adopters, their contraceptive histories, sources of information about the HIUD, and reasons for method adoption. Results were summarized using frequencies, percentages, means, and other descriptive statistics as appropriate. Missing data were not imputed; calculations were based on available case data, with valid denominators (n) reported for each variable in the tables. Because the study was not designed for formal statistical comparisons across the countries, similarities and differences across Kenya, Malawi, and Nigeria were examined descriptively given their differing family planning contexts and stages of HIUD introduction.

### Ethical Considerations

Ethical approval was obtained from the Kenya Medical Research Institute Scientific and Ethics Review Unit, the National Health Research Ethics Committee of Nigeria, the National Health Sciences Research Committee of Malawi, and the FHI 360 Protection of Human Subjects Committee. All study staff completed training on research ethics and the study protocol prior to data collection.

Written informed consent was obtained from all participants before participation. Procedures for participants aged 15-17 years complied with country-specific ethical and legal requirements. In Kenya, parental or guardian permission was obtained for minors except where participants met national definitions of mature or emancipated minors. In Malawi and Nigeria, waivers of parental permission for eligible adolescent participants were approved by national ethics committees. Participants who were unable to read provided consent in the presence of an impartial witness.

To protect confidentiality, interviews were conducted in private locations, participants were assigned unique study identification numbers, and analyses were conducted using de-identified data.

## RESULTS

A total of 2,725 women completed the exit survey, including 798 in Kenya, 706 in Malawi and 1,221 in Nigeria. Figures 1-3 present participant flow through recruitment and survey completion for each country. Among potentially eligible HIUD adopters approached for participation, the vast majority consented to participate and completed the survey.

**Figure 1.**
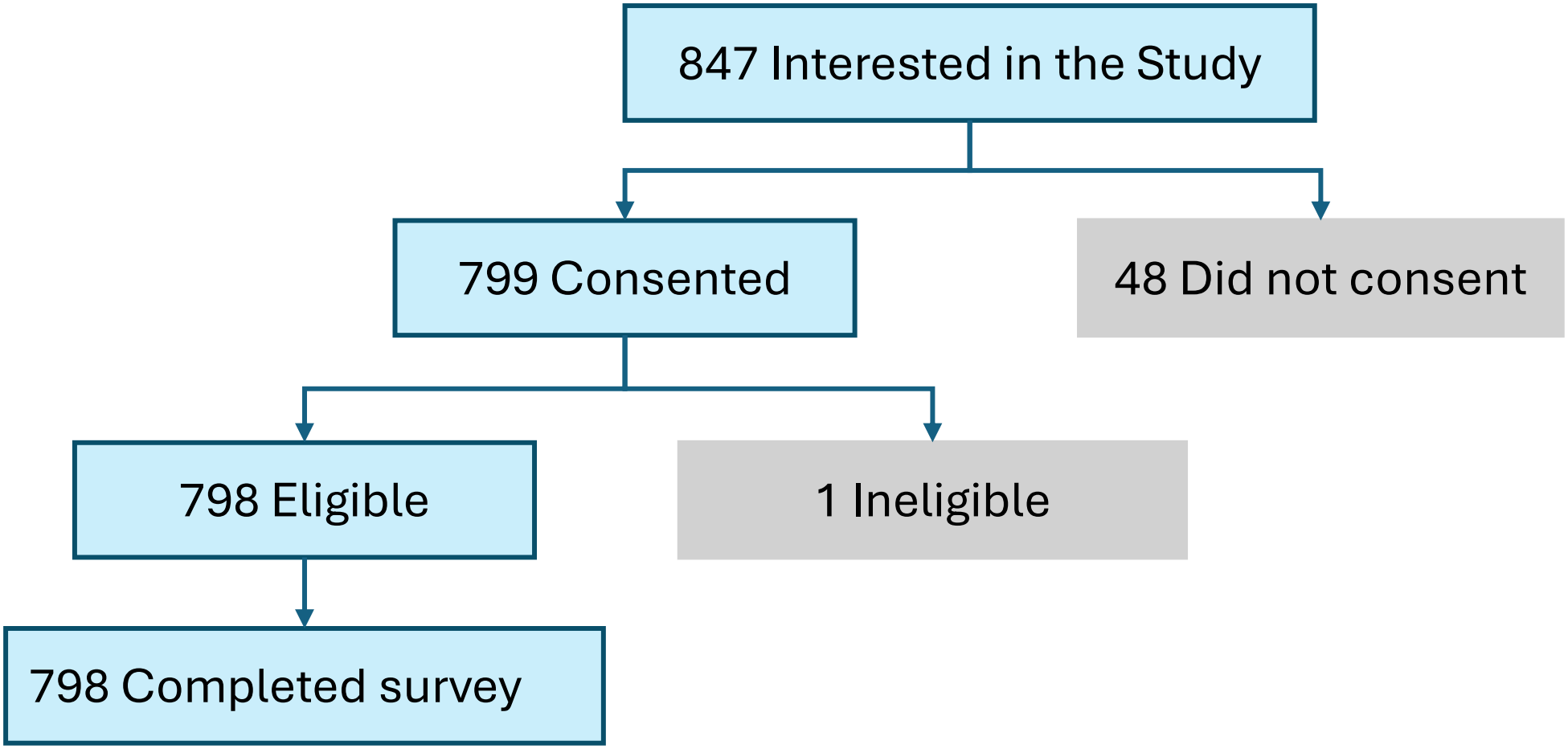
Kenya participant flow diagram

**Figure 2.**
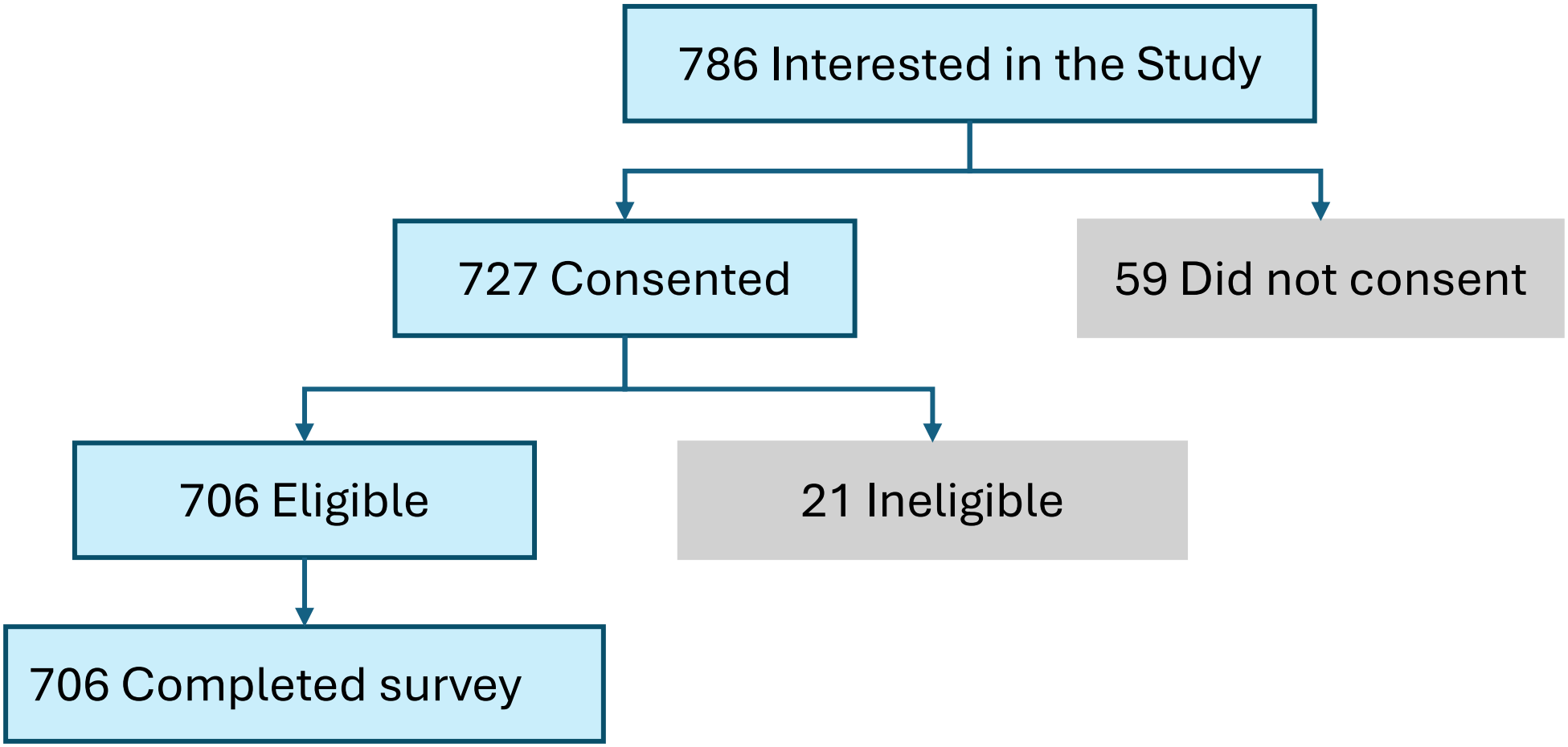
Malawi participant flow diagram

**Figure 3.**
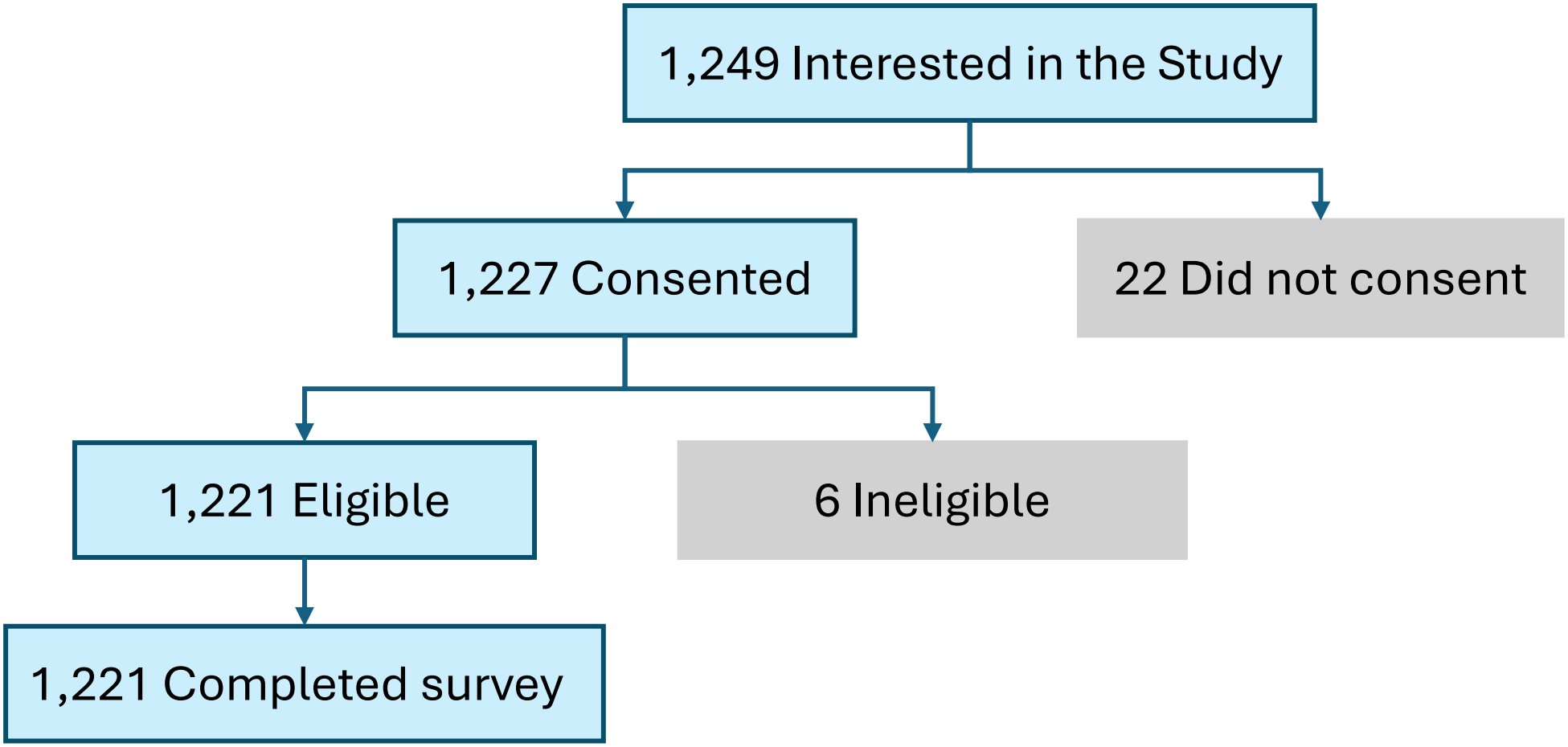
Nigeria participant flow diagram

### Sociodemographic and Reproductive Characteristics

Several participant characteristics were similar across countries (Table 1). Mean age was 30 years in Kenya and Malawi and 32 years in Nigeria. Adolescents 15-19 years represented a small proportion of HIUD adopters, accounting for less than 5% of participants in all countries. However, educational attainment varied considerably, with 85% of participants in Kenya and 84% in Nigeria reporting a secondary education or higher, compared with 57% in Malawi. These differences were broadly consistent with national patterns of educational attainment (5-7). Religious affiliation also reflected country contexts, with most participants in Kenya and Malawi identifying as Christian and a slight majority (53%) of participants in Nigeria identifying as Muslim.

**Table 1.** Sociodemographic characteristics and reproductive history, by country.

| **Characteristic (%)** | **Kenya (n = 798)** | **Malawi (n = 706)** | **Nigeria (n = 1,221)** |
|---|---|---|---|
| **Age (years)** |  |  |  |
| Mean (SD) | 29.6 (6.6) | 30.3 (7.2) | 31.6 (6.3) |
| 15-19 | 3.4 | 4.7 | 1.6 |
| 20-24 | 22.3 | 18.4 | 10.6 |
| 25-29 | 27.4 | 26.9 | 27.0 |
| 30-34 | 23.9 | 23.8 | 28.3 |
| 35-49 | 22.9 | 26.2 | 32.5 |
| **Highest level of school attended** | *n=796* | *n=706* | *n=1220* |
| None | 0.6 | 3.1 | 6.1 |
| Primary | 14.7 | 40.1 | 9.7 |
| Secondary | 46.4 | 39.4 | 43.3 |
| Tertiary | 38.3 | 17.4 | 41.0 |
| **Religion** | *n=797* | *n=706* | *n=1221* |
| Catholic | 23.3 | 12.2 | 13.5 |
| Protestant/other Christian | 71.0 | 78.2 | 33.7 |
| Islam | 3.5 | 9.5 | 52.7 |
| Traditional* | 1.6 | - | 0.1 |
| None | 0.5 | 0.1 | 0.0 |
| **Worked in past 12 months** | 66.2 | 35.6 | 55.0 |
| **Marital status** | *n=797* | *n=706* | *n=1220* |
| Single | 14.1 | 10.3 | 3.0 |
| Cohabitating | 4.8 | 2.0 | 0.7 |
| Married | 80.1 | 83.0 | 94.2 |
| Divorced/separated/widowed | 1.1 | 4.7 | 2.1 |
| **Ever given birth** | 94.0 | 94.3 | 96.8 |
| **Most recent birth, among those who have given birth** | *n=750* | *n=654* | *n=1167* |
| 0-5 months ago | 34.3 | 18.8 | 29.9 |
| 6-11 months ago | 18.0 | 9.3 | 22.2 |
| 12 or more months ago | 47.7 | 71.9 | 47.9 |
| **Mean number of children, among those who have given birth (SD)** | 2.6 (1.4) | 2.4 (1.6) | 3.5 (1.8) |
| **Want a/another child** | *n=796* | n=698 | *n=1211* |
| Yes | 56.9 | 54.2 | 50.5 |
| No | 28.6 | 32.0 | 33.6 |
| Undecided | 14.5 | 13.9 | 15.9 |
| **When do you want another child, among those wanting a/another child** | *n=453* | *n=377* | *n=609* |
| Within the next year | 3.1 | 9.8 | 2.0 |
| More than 1 to 2 years | 6.8 | 9.0 | 11.2 |
| More than 2 to 5 years | 37.1 | 33.7 | 68.8 |
| More than 5 to 10 years | 41.9 | 28.9 | 13.6 |
| More than 10 years | 5.7 | 5.6 | 0.3 |
| Undecided | 5.3 | 13.0 | 4.1 |
| **Menstrual cycle status** | *n=797* | *n=701* | *n=1217* |
| Still having regular periods | 40.5 | 36.7 | 68.9 |
| Periods are irregular | 46.6 | 46.1 | 17.8 |
| Last pregnancy ended within the past two months or currently breastfeeding | 9.0 | 6.7 | 12.5 |
| Menopause | 0.8 | 4.9 | 0.0 |
| Other | 3.2 | 5.7 | 0.9 |

\*Response option not included in Malawi survey.

Employment was common among participants, although prevalence varied by country, ranging from 36% in Malawi to 55% in Nigeria and 66% in Kenya. Among those who worked, most were employed year-round and received cash wages (data not shown).

Across all three countries, HIUD adopters were predominantly married and parous. At least 80% of participants were married and at least 94% had previously given birth. Among women who had previously given birth, participants had an average of two children in Malawi, three in Kenya, and four in Nigeria, and approximately one-third of participants in Kenya and Nigeria had delivered within the previous five months of the survey, compared with less than one-fifth of participants in Malawi.

At least half of participants in all countries desired a future child and, among these participants, most wanted to wait at least two years before becoming pregnant. Most participants in Nigeria (69%) reported having regular menstrual cycles prior to HIUD adoption, compared with 41% of participants in Kenya and 37% in Malawi.

Most participants had prior experience with modern contraception (Table 2). Only 16% of participants in Nigeria, 8% in Malawi, and 7% in Kenya reported never having used a modern method. Previous use of a LARC was reported by 43% of participants in Nigeria, 51% in Malawi and 54% in Kenya, indicating that approximately half of adopters had no prior LARC experience. Prior use of an IUD (copper or hormonal) was reported by 20% of participants in Kenya, compared with 13% in Nigeria and 12% in Malawi. In Kenya, nearly half of the participants were dissatisfied or very dissatisfied with the method they used immediately before adopting the HIUD, compared with about one-third in Nigeria and Malawi.

**Table 2.** Previous family planning use and satisfaction, by country.

| **Characteristic (%)** | **Kenya (n = 798)** | **Malawi (n = 706)** | **Nigeria (n = 1,221)** |
|---|---|---|---|
| **Previous method use** |  |  |  |
| Any contraceptive method | 94.9 | 93.6 | 86.2 |
| Modern contraceptive method | 92.9 | 92.1 | 83.9 |
| LARC | 54.1 | 51.0 | 43.2 |
| Any IUD | 19.9 | 12.2 | 12.5 |
| Copper IUD | 19.3 | 9.1 | 10.3 |
| Hormonal IUD | 0.9 | 3.6 | 2.0 |
| **Method\* used immediately prior to HIUD uptake** | *n=798* | *n=706* | *n=1221* |
| Any contraceptive method | 87.6 | 88.4 | 81.1 |
| Modern contraceptive method | 83.2 | 83.7 | 78.0 |
| LARC | 35.6 | 38.9 | 33.1 |
| Any IUD | 9.9 | 4.1 | 6.8 |
| Copper IUD | 9.5 | 3.8 | 6.0 |
| Hormonal IUD | 0.3 | 0.3 | 0.6 |
| No method, gave birth in past six weeks | 4.8 | 1.7 | 4.7 |
| No method | 7.6 | 9.9 | 14.3 |
| **Satisfaction with method used immediately prior to HIUD uptake** | *n=694* | *n=613* | *n=979* |
| Very satisfied | 20.6 | 23.0 | 24.7 |
| Satisfied | 33.3 | 42.7 | 47.0 |
| Dissatisfied | 37.3 | 25.1 | 26.8 |
| Very dissatisfied | 8.8 | 9.1 | 1.5 |

\*Most effective method, if respondent selected multiple methods

### Sources of HIUD Information and Method Decision-Making

Providers, including community health workers, were the predominant source of information about the HIUD across all three countries (Table 3). Over 90% of participants reported hearing about the method from these sources: 91% in Kenya and Malawi and 96% in Nigeria (data not shown). Approximately half of participants reported deciding to adopt the HIUD during the same visit at which they received the method.

**Table 3.**
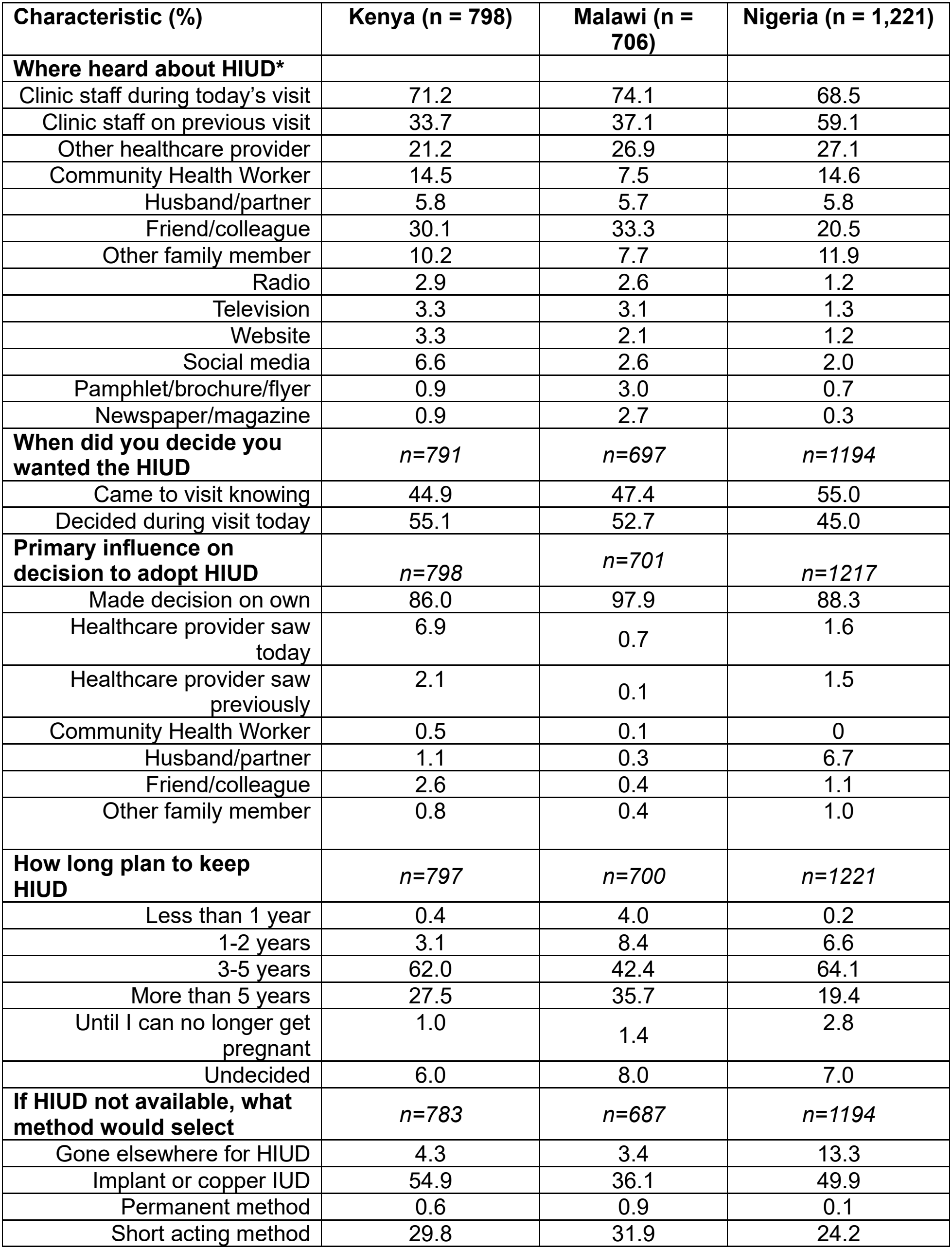
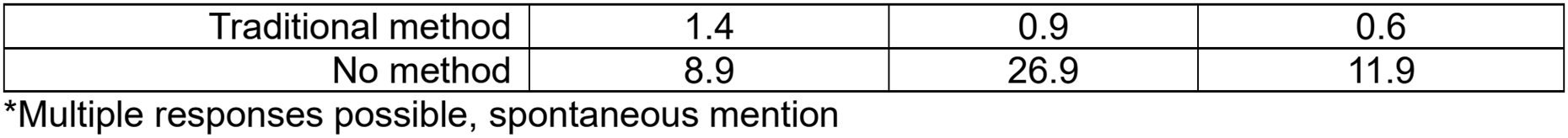
Information sources and decision-making about hormonal IUD, by country.

| **Characteristic (%)** | **Kenya (n = 798)** | **Malawi (n = 706)** | **Nigeria (n = 1,221)** |
|---|---|---|---|
| **Where heard about HIUD\*** |  |  |  |
| Clinic staff during today’s visit | 71.2 | 74.1 | 68.5 |
| Clinic staff on previous visit | 33.7 | 37.1 | 59.1 |
| Other healthcare provider | 21.2 | 26.9 | 27.1 |
| Community Health Worker | 14.5 | 7.5 | 14.6 |
| Husband/partner | 5.8 | 5.7 | 5.8 |
| Friend/colleague | 30.1 | 33.3 | 20.5 |
| Other family member | 10.2 | 7.7 | 11.9 |
| Radio | 2.9 | 2.6 | 1.2 |
| Television | 3.3 | 3.1 | 1.3 |
| Website | 3.3 | 2.1 | 1.2 |
| Social media | 6.6 | 2.6 | 2.0 |
| Pamphlet/brochure/flyer | 0.9 | 3.0 | 0.7 |
| Newspaper/magazine | 0.9 | 2.7 | 0.3 |
| **When did you decide you wanted the HIUD** | *n=791* | *n=697* | *n=1194* |
| Came to visit knowing | 44.9 | 47.4 | 55.0 |
| Decided during visit today | 55.1 | 52.7 | 45.0 |
| **Primary influence on decision to adopt HIUD** | *n=798* | *n=701* | *n=1217* |
| Made decision on own | 86.0 | 97.9 | 88.3 |
| Healthcare provider saw today | 6.9 | 0.7 | 1.6 |
| Healthcare provider saw previously | 2.1 | 0.1 | 1.5 |
| Community Health Worker | 0.5 | 0.1 | 0 |
| Husband/partner | 1.1 | 0.3 | 6.7 |
| Friend/colleague | 2.6 | 0.4 | 1.1 |
| Other family member | 0.8 | 0.4 | 1.0 |
| **How long plan to keep HIUD** | *n=797* | *n=700* | *n=1221* |
| Less than 1 year | 0.4 | 4.0 | 0.2 |
| 1-2 years | 3.1 | 8.4 | 6.6 |
| 3-5 years | 62.0 | 42.4 | 64.1 |
| More than 5 years | 27.5 | 35.7 | 19.4 |
| Until I can no longer get pregnant | 1.0 | 1.4 | 2.8 |
| Undecided | 6.0 | 8.0 | 7.0 |
| **If HIUD not available, what method would select** | *n=783* | *n=687* | *n=1194* |
| Gone elsewhere for HIUD | 4.3 | 3.4 | 13.3 |
| Implant or copper IUD | 54.9 | 36.1 | 49.9 |
| Permanent method | 0.6 | 0.9 | 0.1 |
| Short acting method | 29.8 | 31.9 | 24.2 |
| Traditional method | 1.4 | 0.9 | 0.6 |
| No method | 8.9 | 26.9 | 11.9 |

\*Multiple responses possible, spontaneous mention

Most participants reported making the decision to use the HIUD themselves, with at least 86% indicating that the decision was their own. Across countries, most women (78% to 90%) intended to use the HIUD for at least three years.

### Reasons for Choosing the HIUD

The reasons participants reported for choosing the HIUD were broadly similar across countries (Figure 4). Effectiveness was the most cited primary reason for method adoption in Nigeria (30%) and Malawi (23%) and the third most cited primary reason in Kenya (11%). Long duration was the second most cited primary reason in Kenya (15%), Nigeria (14%) and Malawi (20%). Reduced heavy menstrual bleeding was the most cited primary reason in Kenya (18%), the third most cited primary reason in Nigeria (10%), and the fourth most cited primary reason in Malawi (9%).

**Figure 4.**
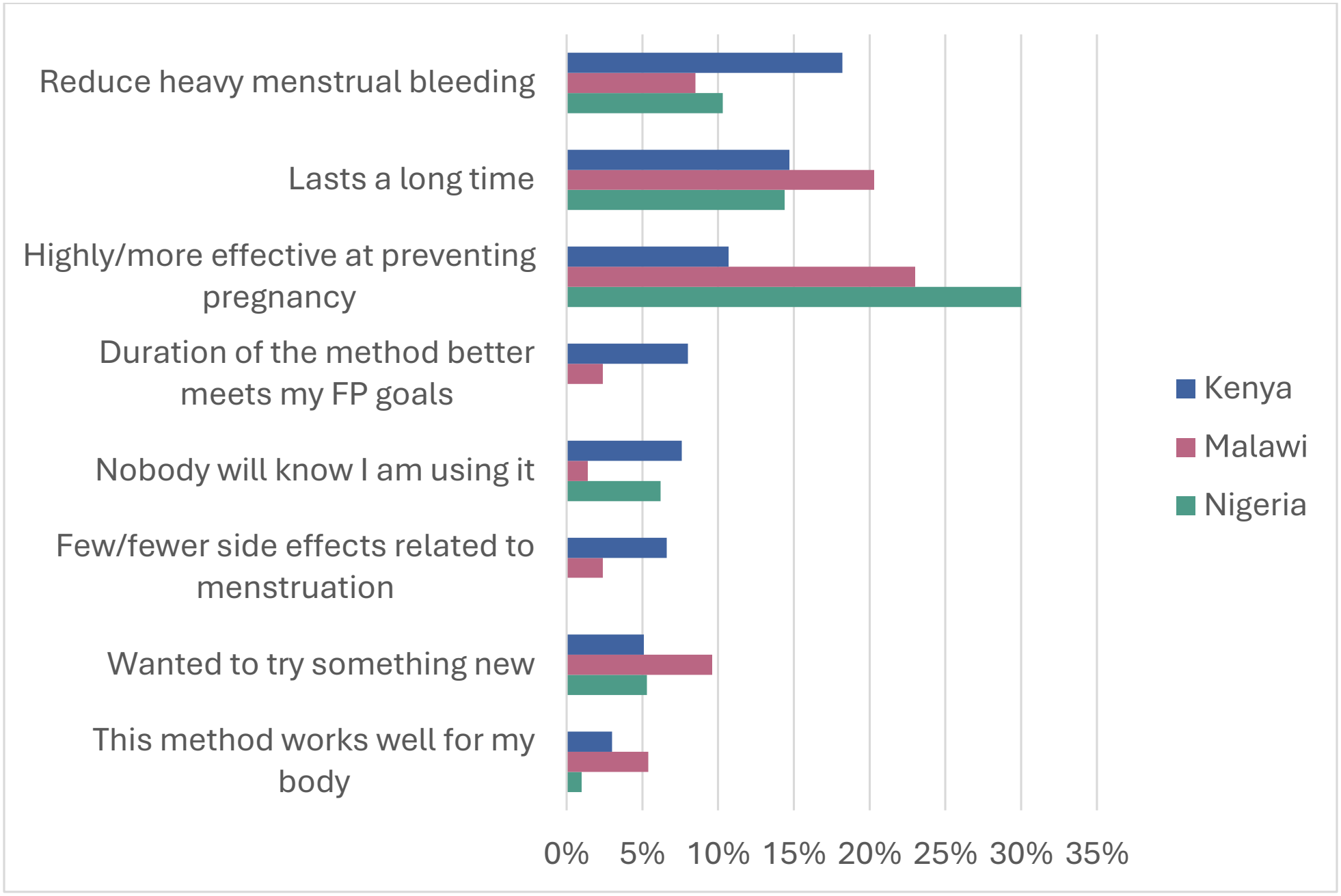
Primary reasons for method choice, by country. *Reasons reported by fewer than 5% of participants in all three countries are not shown.

Other commonly cited reasons varied somewhat across countries. In Kenya, participants frequently reported that the HIUD better met their family planning goals (8%). Discreetness was among the five most cited primary reasons in both Kenya (8%) and Nigeria (6%), while wanting to try something new was among the five most cited primary reasons in Nigeria (5%) and Malawi (10%).

When asked what method they would have selected if the HIUD had not been available, 60% of participants in Malawi, 40% in Kenya and 37% in Nigeria reported that they would have chosen a short-acting, less effective method or no method at all.

## DISCUSSION

This study provides, to our knowledge, the first multi-country assessment of HIUD adopters during routine public-sector service delivery in sub-Saharan Africa. Despite substantial differences in modern contraceptive prevalence and family planning contexts across Nigeria, Kenya, and Malawi, several characteristics of HIUD adopters were remarkably similar. Across countries, adopters were predominantly married, parous women around 30 years of age who had previous experience using modern contraception. Approximately half wanted to have a child or additional children in the future, suggesting that birth spacing may have been an important consideration for many adopters. In contrast, educational attainment varied across countries, broadly reflecting national patterns. However, HIUD adopters appeared more educated than women of reproductive age in the general population in all three countries (5-7).

Approximately half of adopters had never previously used a LARC, suggesting that the HIUD may be attracting women to LARC use for the first time. This is consistent with earlier research suggesting that the HIUD may appeal to women who would not otherwise choose a LARC (9, 13). The finding that more than half of adopters in Malawi and more than one-third in Kenya and Nigeria would have chosen a short-acting method or no method if the HIUD had not been available provides further evidence that the method may broaden contraceptive choice rather than simply replace existing LARC methods. Together, our results reinforce earlier evidence (8-11, 13) and extend it to routine public-sector service delivery across three countries.

Providers were the dominant source of information about the HIUD across all three countries, with most women hearing about the method from a provider and many deciding to adopt it during the same visit in which they received it. These findings underscore the central role of provider counseling during early scale-up, consistent with earlier studies in Nigeria, Kenya and Zambia (9, 13). The importance of provider counseling has also been documented for other vaginally inserted contraceptive methods (15). Heavy reliance on facility-based information also suggests that community-level awareness of the HIUD remains low despite investments in demand generation, consistent with previous studies in which providers identified limited awareness of the method as a barrier to uptake (10, 13). Ensuring that providers receive accurate, comprehensive training and are equipped to effectively communicate both contraceptive and non-contraceptive benefits may therefore be critical to continued expansion of the method. At the same time, provider misinformation regarding HIUD eligibility, as well as provider bias, may limit uptake among women outside the typical adopter profile and contribute to slower overall adoption and inequitable access to the method (16).

While contraceptive effectiveness and duration were among the most cited primary reasons for choosing the HIUD across all settings, beneficial contraceptive-induced menstrual changes also emerged as important considerations in method choice. Reduced heavy menstrual bleeding was the leading reason for choosing the HIUD in Kenya and among the four most cited reasons in Nigeria and Malawi. These findings reinforce evidence that women who adopt the HIUD value the method not only for its contraceptive effectiveness but also for its favorable effects on menstrual bleeding patterns (12). Provider counseling and demand-generation strategies should therefore emphasize both the method’s long-term contraceptive effectiveness and its non-contraceptive benefits, particularly its potential to reduce heavy menstrual bleeding.

Despite the study’s eligibility criteria extending to women aged 15-49 years, relatively few HIUD adopters were between the ages of 15 and 19 years. This finding suggests that adolescents were not a major group of early adopters during public-sector scale-up and underscores the need to better understand barriers to HIUD uptake among younger women. Potential barriers may include limited method awareness, concerns about future fertility, misconceptions regarding IUD use among adolescents, provider bias, and challenges accessing adolescent-friendly contraceptive services (17, 18). The finding that most adopters learned about the HIUD from a provider further suggests that provider counseling may play a critical role in improving adolescent awareness of and access to the method. Given the central role of providers in shaping method awareness and choice, ongoing training and supportive supervision should reinforce evidence-based eligibility guidance and support unbiased, person-centered contraceptive counseling to help ensure equitable access to the HIUD.

### Strengths and Limitations

Several limitations should be considered when interpreting the findings. First, facilities were purposively selected and located in areas prioritized for early HIUD introduction by national governments. These facilities were among the first to receive provider training and commodity supplies and therefore may not be representative of all facilities participating in national scale-up efforts. As a result, findings may not generalize to areas that were not included in the initial phases of introduction.

Second, the survey focused exclusively on women who chose the HIUD. Early adopters may differ systematically from later adopters, women who selected other contraceptive methods, or women with limited access to the HIUD. The higher educational attainment observed among HIUD adopters relative to national populations may reflect characteristics of the populations served by participating facilities or patterns of early adoption of a newly introduced contraceptive method. Although refusal rates were low, the study population likely overrepresents women with access to and willingness to adopt a newly introduced contraceptive method.

Third, the cross-sectional design limits our ability to establish temporality or draw causal conclusions about factors influencing HIUD adoption. Reported information sources, motivations, and contraceptive histories were measured at a single point in time following method adoption.

Finally, findings are based on self-reported data and may be subject to recall bias and social desirability bias. Participants may have underreported or overreported certain experiences, motivations, or perceptions of counseling. To minimize these risks, trained female interviewers conducted surveys in private settings using a standardized questionnaire, and participants were assured that their responses would remain confidential and would not affect the services they received.

Despite these limitations, the study provides important real-world evidence from more than 2,700 HIUD adopters across three countries during routine public-sector service delivery. The large sample size, multi-country design, and use of a standardized survey instrument provide a unique opportunity to examine adopter characteristics and motivations beyond pilot and demonstration settings, generating evidence that can inform ongoing HIUD introduction and scale-up efforts in sub-Saharan Africa and other low- and middle-income countries.

## CONCLUSIONS

The HIUD shows promise as a contraceptive option that can broaden method choice and meet both contraceptive needs and preferences for favorable menstrual bleeding changes in routine public-sector settings. Findings from this multi-country study suggest that the HIUD can attract a broadly similar population of users across diverse public-sector family planning contexts in sub-Saharan Africa. The method appears to extend access to long-acting contraception beyond existing LARC users and offers benefits that align with women’s preferences while also addressing important menstrual bleeding concerns. As countries continue HIUD scale-up, investments in high-quality provider counseling, accurate information on both contraceptive and non-contraceptive benefits, and strategies to improve awareness of and access to the method among younger women may help expand method choice, promote equitable access, and support informed contraceptive decision-making.

## Data Availability

All data produced are available online at: https://doi.org/10.7910/DVN/UI4SLL

## AUTHORS’ CONTRIBUTION (following CRediT - Contributor Role Taxonomy (https://credit.niso.org/))

1. Holly M. Burke^1^ - Conceptualization; Formal Analysis; Funding Acquisition; Methodology; Supervision; Writing - original draft
2. Jessica Mackness^1^ - Data Curation; Formal Analysis; Methodology; Project Administration; Supervision; Validation; Visualization; Writing - original draft
3. Ekerette Emmanuel Udoh^2^ - Investigation; Project Administration; Supervision; Writing - review & editing
4. Winnie Amollo^3^ - Investigation; Project Administration; Supervision; Writing - review & editing
5. Emmanuel Chimwezi^4^ - Investigation; Project Administration; Supervision; Writing - review & editing
6. Alice Olawo^5^ - Conceptualization; Methodology; Supervision; Writing - review & editing
7. Helen Anyasi^6^ - Conceptualization; Methodology; Supervision; Writing - review & editing
8. Elena Lebetkin^1^ - Data Curation; Formal Analysis; Software; Visualization; Writing - review & editing
9. Andrée Sosler^1^ - Conceptualization; Methodology; Supervision; Writing - review & editing
10. Fannie Kachale^4^ - Conceptualization; Methodology; Resources; Supervision; Writing - review & editing
11. Ezechukwu Nwokoma^2^ - Investigation; Project Administration; Supervision; Writing - review & editing
12. Albert Ndwiga^7^ - Conceptualization; Methodology; Resources; Writing - review & editing
13. Mary Mulombe-Phiri^8^ - Conceptualization; Methodology; Resources; Writing - review & editing

## CONFLICT OF INTEREST

The authors declare no conflicts of interest.

## FUNDING STATEMENT

This research was funded by the Bill & Melinda Gates Foundation (Investment ID INV-045483). The funder had no role in study design, data collection and analysis, decision to publish, or preparation of the manuscript.

## DATA AVAILABILITY

The data supporting the findings can be accessed here: https://doi.org/10.7910/DVN/UI4SLL

## ACKNOWLEDGEMENTS

The authors gratefully acknowledge the women who participated in this study and shared their experiences and perspectives. We thank the research assistants and field teams in Kenya, Malawi, and Nigeria for their contributions to data collection, as well as the healthcare providers and staff at participating facilities for their support. We also acknowledge the Ministries of Health in Kenya, Malawi, and Nigeria for their collaboration in the design and implementation of the study.

## Notes

### Competing Interest Statement

The authors have declared no competing interest.

### Author Declarations

Ethical approval was obtained from the Kenya Medical Research Institute Scientific and Ethics Review Unit, the National Health Research Ethics Committee of Nigeria, the National Health Sciences Research Committee of Malawi, and the FHI 360 Protection of Human Subjects Committee.

